# Prone to Error: A Multicenter Study Finds Low Sensitivity of ICD-10-PCS Codes for Prone Positioning

**DOI:** 10.64898/2026.12.18.26370885

**Authors:** Claudia Bennett-Caso, Bhavana K. Ambil, Wan-Ting Liao, Kaveri Chhikara, Brenna Park-Egan, Nicholas E. Ingraham, Patrick G. Lyons, Kevin G. Buell, Gary E. Weissman, William F. Parker, Alexander C. Ortiz, Juan C. Rojas, Vaishvik Chaudhari, Benjamin E. Schmid, Aartik Sarma, Dema Therese Maria Palathingal, Andrew Willmore, Casey Eddington, CLIF Consortium, Emily Vail, Anna K. Barker, Anica C. Law, Chad H. Hochberg, Catherine A. Gao

**Affiliations:** Department of Medicine, Northwestern University Feinberg School of Medicine, Chicago IL; Division of Pulmonary and Critical Care, Department of Medicine, Northwestern University Feinberg School of Medicine, Chicago IL; Division of Pulmonary and Critical Care, Department of Medicine, University of Chicago, Chicago, Illinois; Division of Pulmonary, Allergy, and Critical Care Medicine, Department of Medicine, Oregon Health & Science University; Division of Pulmonary, Allergy, and Critical Care Medicine, Department of Medicine, University of Minnesota Medical School; University of Minnesota; Division of Informatics, Clinical Epidemiology, and Translational Data Science, Oregon Health & Science University; Center for AI-Enabled Learning Health Science, Oregon Health & Science University; Division of Pulmonary, Critical Care and Sleep Medicine, Department of Internal Medicine, Rush University, Chicago, IL; Palliative and Advanced Illness Research (PAIR) Center, University of Pennsylvania Perelman School of Medicine, Philadelphia, PA, USA; Department of Public Health Sciences, University of Chicago, Chicago, Illinois; Division of Pulmonary, Allergy, and Critical Care, Perelman School of Medicine, University of Pennsylvania, Philadelphia, PA, USA; Division of Pulmonary, Critical Care, Allergy, and Sleep Medicine, Department of Medicine, University of California, San Francisco; Joint Program in Computational Precision Health, University of California, San Francisco and University of California, Berkeley; Center for Precision Research in Critical Care, University of California, San Francisco; Division of Anesthesiology and Critical Care, Department of Anesthesiology, Hospital of the University of Pennsylvania, Philadelphia, PA; Division of Pulmonary and Critical Care Medicine, Department of Internal Medicine, University of Michigan Medical School, Ann Arbor; Division of Pulmonary, Allergy, Sleep & Critical Care Medicine, Department of Internal Medicine, Boston University Chobanian & Avedisian School of Medicine, Boston, MA; Division of Pulmonary and Critical Care Medicine, Department of Medicine, Johns Hopkins University, Baltimore, MD

## Abstract

**Background:** ICD-10-PCS codes for prone positioning were introduced in October 2023 to facilitate claims-based surveillance. We evaluated their accuracy across multiple health systems.

**Methods:** We conducted a retrospective cohort study of mechanically ventilated adults meeting modified PROSEVA criteria across nine US health systems from October 2023 through December 2025. We assessed coding sensitivity and specificity using electronic health record flowsheet documentation as the reference standard. Invasive mechanical ventilation codes served as an internal comparator.

**Results:** Among 1,284 eligible hospitalizations, 429 (33.4%) had documented prone positioning. Pooled sensitivity of prone positioning codes was 29% (95% CI, 17–41%), ranging from 0% to 52% across health systems, with specificity of 99–100%. Mechanical ventilation codes had a pooled sensitivity of 99% (95% CI, 97– 100%). Prone positioning code sensitivity remained low over time, without improvement in 2025 compared with 2024.

**Conclusions:** ICD-10-PCS codes for prone positioning demonstrated high specificity but low and variable sensitivity across health systems, limiting their utility for claims-based research and quality measurement.

## Background

Since the landmark PROSEVA trial, it has been well recognized that prone positioning reduces mortality in severe acute respiratory distress syndrome.^1^ Understanding how prone positioning is used across health systems is a priority for both quality measurement and comparative effectiveness research, however prone positioning in clinical practice remains poorly characterized because measuring it’s use at scale is challenging. The use of dedicated ICD-10 Procedure Coding System (ICD-10-PCS) codes was therefore proposed to enable surveillance of proning practices, benchmarking across hospitals, and evaluation of adherence to guideline recommendations.^2^ On October 1, 2023, ICD-10-PCS codes for prone positioning of the intubated patient took effect, raising the prospect of large-scale claims-based study of this intervention. However, administrative codes have had variable performances with inconsistent sensitivities for detecting their target procedure/condition (12-80%).^3–5^

We sought to evaluate the accuracy of ICD-10-PCS codes for prone positioning against a gold-standard of nurse and respiratory therapy documentation of position in electronic health record (EHR) flowsheets. Given known limitations in the sensitivity of administrative procedure codes, we also evaluated ICD-10-PCS codes for invasive mechanical ventilation in the same cohort as an internal comparator to assess whether differences in coding performance were specific to prone positioning or reflected broader limitations in procedural coding.

## Methods

We conducted a secondary analysis using Barker et al.’s^6^ retrospective cohort study definition of prone positioning across the Common Longitudinal ICU data Format (CLIF) consortium. CLIF is a federated critical care data network that harmonizes electronic health record data across participating health systems,^7^.^8–10^ Each health system consulted with their local institutional review board who either provided ethical approval for the study or confirmed that no ethical approval was required (listed in **Supplemental File 1**).

Encounters were included from October 2023 (the start of ICD-10-PCS coding for proning) through December 2025. Cohort inclusion criteria were based on the landmark PROSEVA trial of prone positioning in Acute Respiratory Distress Syndrome (ARDS) and included adults (≥18 years) receiving invasive mechanical ventilation with moderate-to-severe acute hypoxemic respiratory failure, defined as a PaO2/FiO2 ≤ 150 mm Hg on FiO2 ≥ 0.6 and PEEP ≥ 5 cm H2O within 36 hours of intubation, confirmed on a second blood gas 12–24 hours later. Previous work found that similarly defined EHR classifiers have acceptable performance for identifying patients with moderate-severe ARDS.^11^ As in the parent study, we excluded patients whose ventilation began outside the local health system, those with tracheostomy, and those in a procedural or surgical location within 48 hours of meeting criteria. Prone positioning ICD-10-PCS codes were 5A09B5K: <8 hrs ventilated in prone positioning, 5A09C5K: 8-24 hrs ventilated in prone positioning, 5A09D5K: >24 hrs ventilated in prone positioning.

The reference standard was prone positioning documented in EHR flowsheets. Previous studies have validated this method at separate health systems and found that EHR documentation has near perfect accuracy compared to manual chart review.^12,13^ Patients were classified as having undergone prone positioning if documented in patient positioning flowsheets during the hospitalization as described by Barker et al.^6^ Patients were classified as having an ICD-10-PCS indication of proning if at least one qualifying procedure code was recorded during the hospitalization. As an internal control for which we expected moderate concordance, we also identified mechanical ventilation using ICD-10-PCS codes 5A1935Z (less than 24 consecutive hours), 5A1945Z (24–96 consecutive hours), and 5A1955Z (greater than 96 consecutive hours) for respiratory ventilation. As a reference standard for mechanical ventilation, we used documentation of mechanical ventilation in the respiratory flowsheets. Ventilator characteristics were reported at the time PROSEVA criteria were met. Missing or unknown data are reported as such, without any imputation. The unit of analysis was a patient hospitalization.

Demographic data were reported as n (%) and mean, with a range of medians reported when pooling across health systems. We calculated sensitivity and specificity of the codes within each health system and assessed pooled sensitivity and between site variation in sensitivity. To accomplish this using federated methods, we fit an intercept-only logistic regression model to aggregate counts (i.e. true positives and false negatives for sensitivity) from site-level tables of concordance between flowsheet and ICD-10 procedure codes and include a random effect term for site. From these models we were then able to estimate the pooled sensitivity, and calculated 95% confidence intervals using the profile method given small number of sites. Specificity was not assessed with these methods as there were too few false positives, and no 95% CI is calculable. To quantify between site variability we calculated the intraclass correlation coefficient from the fit mixed effects logistic regression model. To examine if there was a delay in coding uptake, we subset analysis by 2023-2024 and 2025, for the sites that had that data. We followed the STROBE guidelines for observational studies (**Supplemental File 2)**. The code for the project is available at: https://github.com/Common-Longitudinal-ICU-data-Format/CLIF_Proning_ICD10_Validation/

## Results

This study included results from Northwestern, Rush University Medical Center, University of Chicago, Johns Hopkins, University of Michigan, Oregon Health & Science University, University of Pennsylvania, University of California San Francisco, and University of Minnesota; three sites did not have data for 2025. The cohort was composed of 1284 proning-eligible patients, 429 of whom were proned (**Table 1**). Sites contributed a median [Q1, Q3] or 133 [71, 240] patients. The mean age was 59 (SD 16.2) years. The median SOFA score was 8-11 across sites. The overall mortality rate was 59%. Additional details about the parent cohort’s ventilator and proning characteristics can be found in the parent paper.^6^

**Table 1.** Cohort demographics and ventilation characteristics, stratified by proning status. Continuous variables are reported as mean (SD) or as a range of medians across sites. For variables labeled “median range”, we calculated the median within each participating site and reported the lowest to highest site-level median. Categorical variables are reported as n (%). To protect patient privacy, sites censor low counts of 1–9 as <10 before pooling. For any pooled cell with masked counts, ≥N gives the lower bound, with N equal to the sum of known site counts plus one per masked site; because of this, rows may not exactly add up to column totals. % are provided when exact numbers were available. *’Other’ Race category includes American Indian or Alaska Native, Asian, Black or African American, Native Hawaiian or Other Pacific Islander, and Other.

| **Characteristic** | **Overall** | **Not proned** | **Proned** |
|---|---|---|---|
| Total patients | 1284 | 855 | 429 |
| Age, years, mean (SD) | 59.0 (16.2) | 59.1 (16.5) | 58.6 (15.4) |
| BMI, mean (SD) | 30.6 (10.3) | 30.8 (10.7) | 30.0 (9.7) |
| **Gender, n (%)** |  |  |  |
| Female | 565 (44.0%) | ≥337 | ≥192 |
| Male | 719 (56.0%) | ≥492 | ≥189 |
| **Race, n (%)** |  |  |  |
| White | ≥717 | ≥461 | ≥255 |
| Other* | ≥474 | ≥306 | ≥98 |
| Unknown | ≥33 | ≥18 | ≥5 |
| **Ethnicity, n (%)** |  |  |  |
| Hispanic | ≥65 | ≥35 | ≥20 |
| Non-Hispanic | 1070 (83.3%) | ≥699 | ≥361 |
| Unknown | ≥93 | ≥72 | ≥25 |
| **Outcomes** |  |  |  |
| Death or hospice, n (%) | 757 (59.0%) | ≥500 | ≥244 |

Proning ICD10-PCS codes were highly specific for patients meeting PROSEVA proning criteria, but with variable and overall low sensitivity. Sensitivity varied between sites, ranging from 0% to 52%; the pooled sensitivity was 29% (95% CI: 17–41%) (**Figure 1A**). Specificity was consistently high across all nine sites, ranging from 99-100%. The ventilation ICD codes had high sensitivity across all nine sites, ranging from 90-100%; the pooled sensitivity was 99% (95% CI: 97–100%) (**Figure 1B**). In the temporal subanalysis **(Supplemental Figure 1)**, pooled prone ICD sensitivity remained similarly low between 2023–2024 (29%, 95% CI: 18–41%) and 2025 (31%, 95% CI: 18–42%), with persistent between-site variation despite three sites having no eligible cohort in 2025. The overall ICC was 0.114, with lower estimates in the temporal subanalyses (0.085 in 2023–2024 and 0.026 in 2025), suggesting decreasing between-site heterogeneity in prone ICD sensitivity despite comparable pooled sensitivity across the two periods, although fewer sites contributed data in 2025.

**Figure 1.**
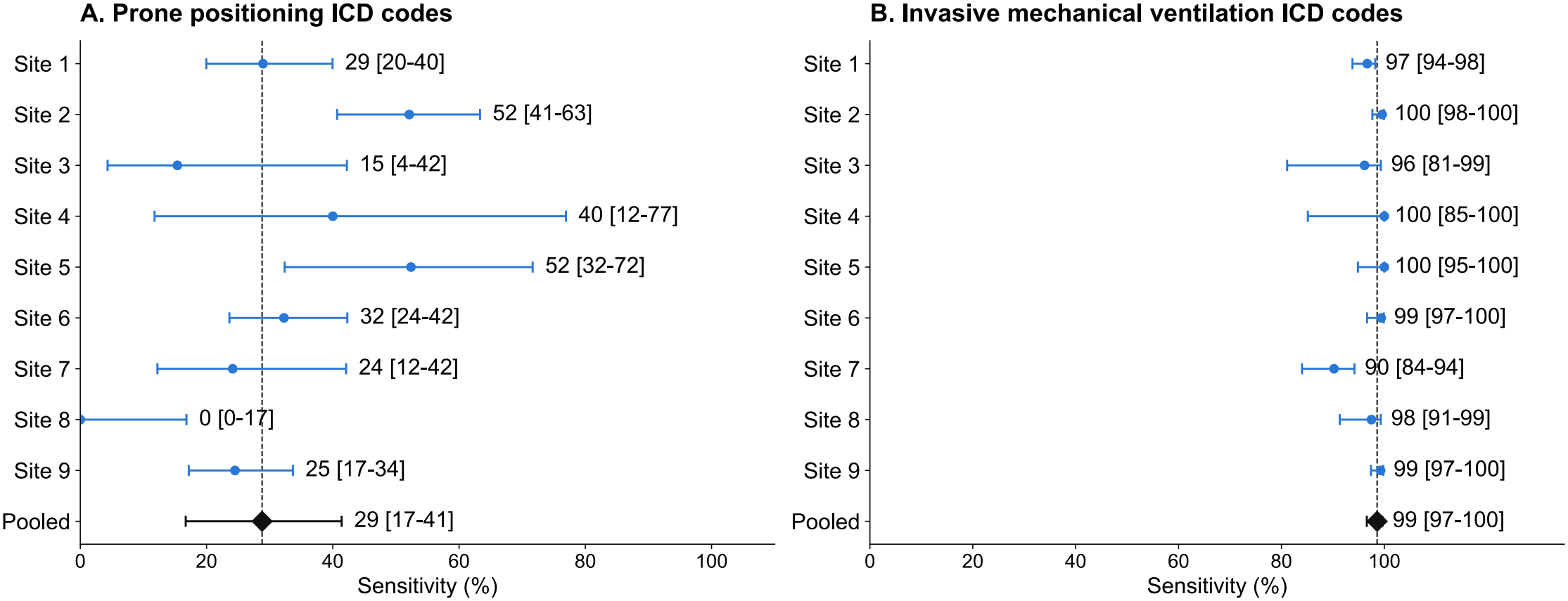
Sensitivity of ICD-10-PCS prone positioning (A) and ventilation codes (B) compared against flowsheet documentation, by health system, with 95% confidence intervals. Points and bars show sensitivity estimates and 95% confidence intervals. The pooled estimate comes from a random-intercept logistic model.

## Discussion

In this multicenter study evaluating the validity of newly introduced ICD-10-PCS codes for prone positioning against a gold standard of flowsheet documentation of position, we found that the codes were highly specific but had limited sensitivity, identifying only 0%-53% of patients with flowsheet-documented prone positioning across participating health systems. Thus, depending on the health system, 47%-100% of patients who underwent prone positioning were not identified by administrative coding. Importantly, sensitivity varied substantially across health systems, despite consistently high specificity. These results suggest that studies using ICD codes to study proning may not be reliable, akin to prior studies reporting variable sensitivity across other ICD codes.^3,5^

In contrast, ICD-10-PCS codes for invasive mechanical ventilation demonstrated substantially higher sensitivity in the same cohort and across the same health systems, with notably higher sensitivity that prior studies^14^ This finding suggests that the undercapture of prone positioning is not simply a consequence of generalized limitations in procedural coding, but may reflect challenges specific to the documentation, coding, or billing of prone positioning. Unlike ventilation duration, which determines Diagnosis Related Group (DRG) assignment, proning codes do not affect reimbursement, and proning is documented primarily in nursing and respiratory therapy flowsheets that coders may not review. Additionally, as the codes only took effect in October 2023, our findings may reflect delayed uptake into local coding workflows, although we did not see an uptake in sensitivity over time. The observed between-institution variation further suggests that local coding workflows and documentation practices may influence whether prone positioning is captured in administrative data, in addition to provider^13^ and hospital variation^15^ in proning practices. To our knowledge, this is the first study examining the performance of ICD codes for proning.

Limitations to our study are that the position flowsheet documentation used to define the reference standard for proning is itself imperfect and may miss brief, aborted or otherwise undocumented proning sessions. Small numbers of proned patients at some sites can yield imprecise site-level sensitivity estimates with wide confidence intervals. While the CLIF Consortium includes both academic and community hospitals, it may not represent practices across all US hospitals, particularly those with different coding practices or EHR infrastructure.

ICD-10-PCS codes for prone positioning have high specificity but limited and variable sensitivity across health systems, resulting in substantial undercapture of patients undergoing prone positioning. Although these codes may identify patients with documented prone positioning with high confidence, their current sensitivity limits their utility for multicenter administrative analyses and quality measurement. Improved standardization of clinical documentation and coding workflows, potentially through direct integration of nursing flowsheet documentation into coding processes, may improve capture of this important intervention.

## Supporting information

STROBE Checklist

CLIF Consortium Authors

## Acknowledgments

We would like to acknowledge the POND (PCCM Outcomes Nexus of Discovery) group for early feedback on the project.

## AI Use

Claude (Anthropic) was used to help develop code; authors examined and ran code and take responsibility for results. ChatGPT (OpenAI) was used to help proofread; authors take responsibility for the resulting manuscript.

## Author contributions

CAG and EV conceptualized the study, with study design feedback from CHH and AL. Using the cohorting script previously developed by AKB and CHH, CAG drafted the ICD analysis code and WTL revised it and coordinated running across the consortium, along with writing aggregation code; CHH wrote the statistical pooling analysis code. CBC, BKA, CHH, and CAG drafted the manuscript. All other authors contributed to running the code at their CLIF site, acquiring funding, maintaining the database, and contributing aggregated results. All authors reviewed the final manuscript.

## Data availability

Source code is publicly available at https://github.com/Common-Longitudinal-ICU-data-Format/CLIF_Proning_ICD10_Validation. Individual-level patient data cannot be shared due to institutional data security restrictions. However, we welcome opportunities for collaboration through CLIF-based federated projects using aggregated data.

---

**Supplemental Figure 1.**
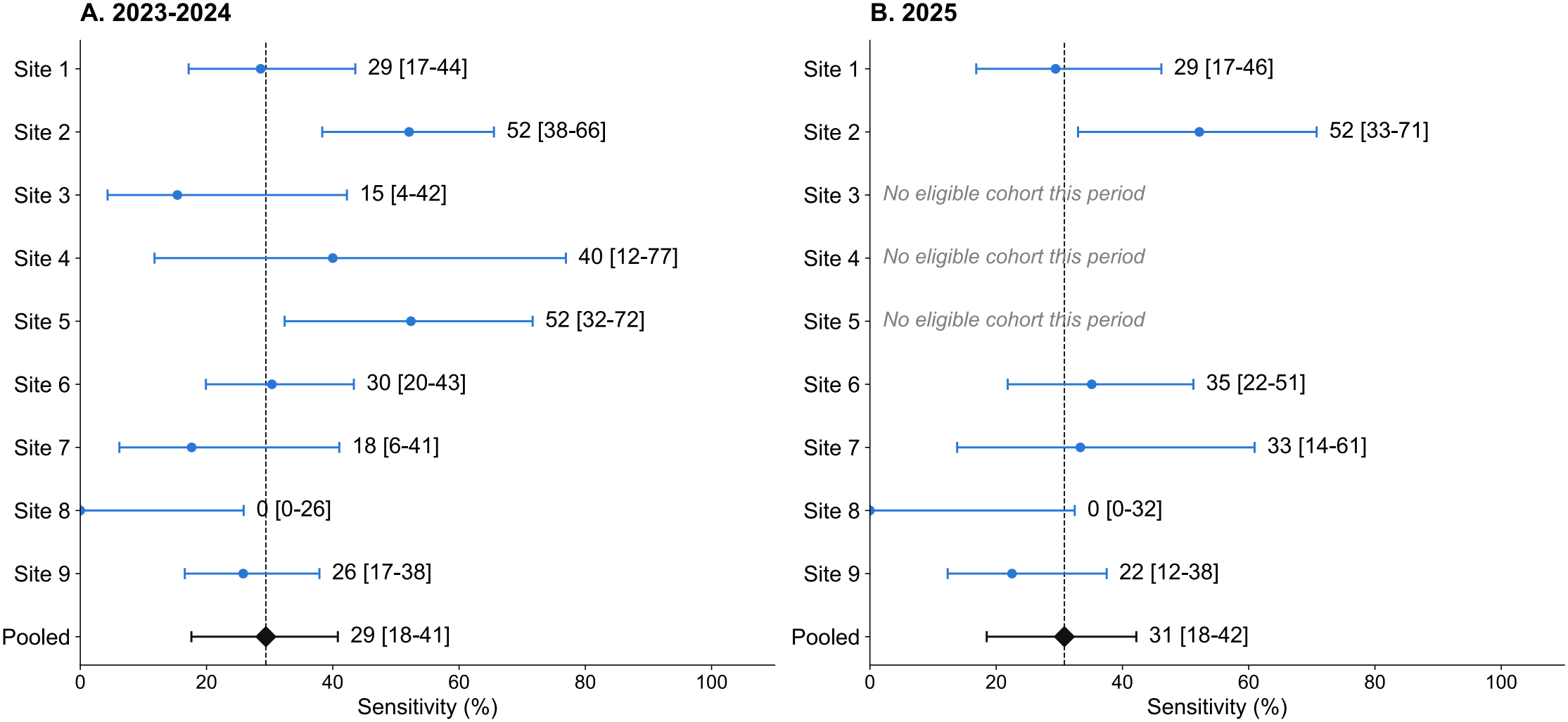
Proning ICD-10 sensitivity by site and study period. Points and bars show sensitivity estimates and 95% confidence intervals. The pooled estimate comes from a random-intercept logistic model for each period.

## Supplemental File 1

CLIF Health System IRB Exemptions/Approvals

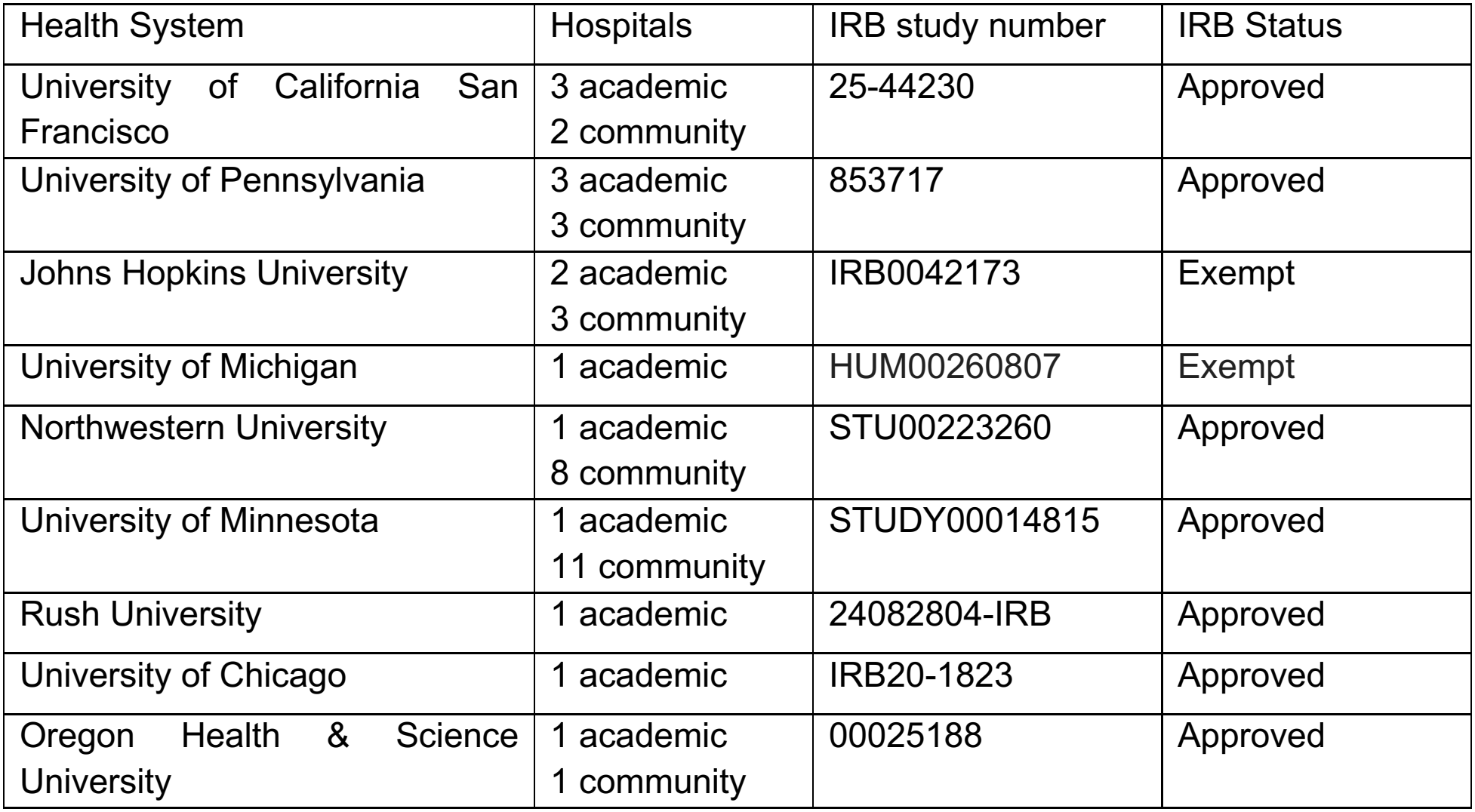

## Supplemental File 2

STROBE Checklist (attached separately)

## Supplemental File 3

CLIF Consortium author list (attached separately)

