## Supplementary material for "Prone to Error: A Multicenter Study Finds Low Sensitivity of ICD-10-PCS Codes for Prone Positioning": STROBE Checklist

**Supplemental File 2**

STROBE Checklist

|  | **Item No.** | **Recommendation** | **Page  No.** | **Relevant text from manuscript** |
| --- | --- | --- | --- | --- |
| **Title and abstract** | 1 | (*a*) Indicate the study’s design with a commonly used term in the title or the abstract | 1 | “Multicenter study” |
|  |  | (*b*) Provide in the abstract an informative and balanced summary of what was done and what was found | 1 | See abstract |
| **Introduction** | | | |  |
| Background/rationale | 2 | Explain the scientific background and rationale for the investigation being reported | 3 | Within the “Background” section, paragraph 1 provides scientific background and rationale. |
| Objectives | 3 | State specific objectives, including any prespecified hypotheses | 3 | Within the “Background” section, paragraph 2 provides study objective. |
| **Methods** | | | |  |
| Study design | 4 | Present key elements of study design early in the paper | 3, 4 | Methods section outlines all key elements of study design |
| Setting | 5 | Describe the setting, locations, and relevant dates, including periods of recruitment, exposure, follow-up, and data collection | 3 | Paragraph 1 of the Methods section outlines duration and setting. |
| Participants | 6 | (*a*) *Cohort study*—Give the eligibility criteria, and the sources and methods of selection of participants. Describe methods of follow-up | 3, 4 | Paragraph 2 of the Methods section outlines cohort inclusion/exclusion criteria. |
|  |  | (*b*) *Cohort study*—For matched studies, give matching criteria and number of exposed and unexposed | Not applicable | Not applicable |
| Variables | 7 | Clearly define all outcomes, exposures, predictors, potential confounders, and effect modifiers. Give diagnostic criteria, if applicable | 4 | Paragraph 3 of the Methods section outlines outcomes |
| Data sources/ measurement | 8* | For each variable of interest, give sources of data and details of methods of assessment (measurement). Describe comparability of assessment methods if there is more than one group | 4 | Paragraph 4 of the Methods section gives measurement details. Paragraph 3 mentions the control group. |
| Bias | 9 | Describe any efforts to address potential sources of bias | 4 | Paragraph 4 of Methods section mentions using Cochran’s Q statistic as well as how measurement was reported to address bias & sampling error. |
| Study size | 10 | Explain how the study size was arrived at | 3, 4 | Paragraph 1 & 2 of Methods section mention how the time frame and inclusion criteria formed study size. |

| Quantitative variables | 11 | Explain how quantitative variables were handled in the analyses. If applicable, describe which groupings were chosen and why | 4 | Paragraph 4 of Methods |
| --- | --- | --- | --- | --- |
| Statistical methods | 12 | (*a*) Describe all statistical methods, including those used to control for confounding | 4 | Paragraph 4 of Methods |
|  |  | (*b*) Describe any methods used to examine subgroups and interactions | 4 | Paragraph 3 of Methods |
|  |  | (*c*) Explain how missing data were addressed | 4 | Methods |
|  |  | (*d*) *Cohort study*—If applicable, explain how loss to follow-up was addressed | Not applicable | Not applicable |
|  |  | (*e*) Describe any sensitivity analyses | 4 | Paragraph 3 & 4 of Methods |
| **Results** | | | | |
| Participants | 13* | (a) Report numbers of individuals at each stage of study—eg numbers potentially eligible, examined for eligibility, confirmed eligible, included in the study, completing follow-up, and analysed | 4 | Paragraph 1 of Results |
|  |  | (b) Give reasons for non-participation at each stage | 4 | Exclusion criteria described in methods |
|  |  | (c) Consider use of a flow diagram | Not applicable | Not applicable |
| Descriptive data | 14* | (a) Give characteristics of study participants (eg demographic, clinical, social) and information on exposures and potential confounders | 5 | Table 1 |
|  |  | (b) Indicate number of participants with missing data for each variable of interest | 5 | Table 1 |
|  |  | (c) *Cohort study*—Summarise follow-up time (eg, average and total amount) | Not applicable | Not applicable |
| Outcome data | 15* | *Cohort study*—Report numbers of outcome events or summary measures over time | 6 | Figure 1 |
| Main results | 16 | (*a*) Give unadjusted estimates and, if applicable, confounder-adjusted estimates and their precision (eg, 95% confidence interval). Make clear which confounders were adjusted for and why they were included | 4, 5 | Unadjusted estimates and fixed-effect pool estimates given |
|  |  | (*b*) Report category boundaries when continuous variables were categorized | Not applicable | Not applicable |
|  |  | (*c*) If relevant, consider translating estimates of relative risk into absolute risk for a meaningful time period | Not applicable | Not applicable |

| Other analyses | 17 | Report other analyses done—eg analyses of subgroups and interactions, and sensitivity analyses | 4 | Methods |
| --- | --- | --- | --- | --- |
| **Discussion** | | | | |
| Key results | 18 | Summarise key results with reference to study objectives | 6 | Paragraph 1 of Discussion |
| Limitations | 19 | Discuss limitations of the study, taking into account sources of potential bias or imprecision. Discuss both direction and magnitude of any potential bias | 6, 7 | Paragraph 3 of Discussion |
| Interpretation | 20 | Give a cautious overall interpretation of results considering objectives, limitations, multiplicity of analyses, results from similar studies, and other relevant evidence | 7 | Paragraph 4 of Discussion |
| Generalisability | 21 | Discuss the generalisability (external validity) of the study results | 7 | Paragraph 4 of Discussion |
| **Other information** | |  | | |
| Funding | 22 | Give the source of funding and the role of the funders for the present study and, if applicable, for the original study on which the present article is based | 2 | Funding sources listed |
